# A multilevel analysis of childhood immunization coverage, trends and associated determinants in sub-Saharan Africa: evidence from Demographic and Health Surveys, 1997–2025

**DOI:** 10.64898/2026.12.27.26371569

**Authors:** Haile Mekonnen Fenta, Hudson Mumbole, Mushili Chola, Amos Kipkorir Langat, Setegn Muche Fenta, Wale-Orojo Oluwaseun Ayobami, A. Kofi Amegah, Pearl Sefakor Dzebu

**Author notes:** Corresponding author: Hudson Mumbole.

## Abstract

Routine childhood vaccination prevents illness and death, but completing the basic vaccine series requires repeated contact with immunization services. This study assessed vaccination coverage, within-country trends, and factors associated with series completion in sub-Saharan Africa. The analysis used repeated cross-sectional Demographic and Health Surveys with reference years from 1997 to 2025 and included living children aged 12–23 months. Coverage estimates incorporated survey weights, and trend models included country fixed effects. Logistic mixed models with random intercepts for survey round and primary sampling unit (PSU) estimated associations with series completion. A separate survey-design-weighted logistic model assessed the sensitivity of these associations.

Across 133 survey rounds in 37 countries, 233,296 children had classifiable vaccination histories. Median basic vaccination coverage across rounds was 55.2% (interquartile range 38.2%–69.1%). Across rounds, an average of 17.8% of children had received no diphtheria, tetanus and pertussis-containing vaccine (DTP), and 18.6% of first-dose recipients had not received the third dose. In the pooled within-country analysis, the odds of completing the basic series increased by 24% per decade (95% confidence interval [CI] 22%–27%). Coverage increased by an average of 4.9 percentage points among the 15 countries represented in both the earliest and latest periods. Children in the richest households had higher odds of completion than those in the poorest households (adjusted odds ratio 2.03, 95% CI 1.93–2.13). The survey-design-weighted estimate was 1.80 (95% CI 1.69–1.92).

Overall gains coexisted with setbacks in individual countries and substantial differences by household wealth. Monitoring first-dose access, series completion, and wealth gaps separately can help immunization programs distinguish where to reach children who have never received DTP and where to follow up with children who started the series.

## Introduction

Routine childhood vaccination reduces illness and death from vaccine-preventable diseases. A modelling study of the first 50 years of the Expanded Program on Immunization estimated that vaccination averted 154 million deaths globally between 1974 and 2024 [1]. Despite this progress, WHO and UNICEF estimated that in 2025 global coverage reached 90% for the first dose of a diphtheria, tetanus and pertussis-containing vaccine (DTP1) and 85% for the third dose (DTP3) [2]. These doses mark different stages of engagement with routine services. DTP1 indicates initial contact with the vaccination program, while DTP3 reflects completion of a multidose series. A child may receive some vaccines while remaining unprotected against other diseases covered by the basic schedule.

Vaccination coverage in sub-Saharan Africa varies between and within countries. A DHS analysis of 25 countries documented pro-rich inequalities in full vaccination in most settings and reported associations with maternal education, antenatal care and facility delivery [3]. A separate analysis of 34 countries examined geographic variation at national and subregional levels [4]. Research using 104 DHS rounds from 38 African countries has also examined changes in DTP coverage and geographic inequalities over time [5]. These studies inform the choice of outcomes and covariates. This study applied one documented set of coding rules to repeated DHS rounds, retain country-specific trajectories, and assess how inequalities in initiation and completion differ across time and place.

Comparisons across calendar periods are difficult when countries enter and leave the survey series. Changes in questionnaires and in the recording of vaccine formulations can also affect comparisons [6]. To distinguish changes within countries from differences in participation, we estimated country-round coverage and then analyzed repeated observations within countries. We also compared an explicitly defined common set of countries across periods.

We estimated coverage of the basic childhood vaccine series, quantified temporal and socioeconomic differences, and examined child, maternal, household, and residential factors associated with completion. The analysis used repeated national survey rounds and distinguished associations conditional on sampling clusters from those obtained with survey-design weighting.

## Materials and methods

### Study design and survey selection

We conducted a repeated cross-sectional secondary analysis of national Demographic and Health Surveys (DHS) in sub-Saharan Africa, defined using United Nations M49 [7]. We screened locally available Children’s Recode files with DHS reference years 1997–2025 using the survey metadata [8]. The survey reference year determined primary inclusion. The strict analysis required published fieldwork to fall entirely between January 1997 and December 2025. Kenya and Nigeria were included under their 2025 reference labels in the primary analysis although fieldwork continued into 2026. We excluded separate facility, malaria, and subnational surveys.

The DHS reference year defines eligibility and the descriptive periods. For surveys spanning two calendar years, we retained the complete survey round under its DHS label and used the estimated interview date for regression. The strict-window analysis excluded an entire round when any published fieldwork fell outside January 1997 through December 2025. This preserves each round’s sampling design and distinguishes changes in the survey series from changes in the calendar cutoff.

The analytical population comprised living children aged 12–23 completed months at interview with usable sampling information. We used the recorded age in months where available and the difference between the interview and birth century-month codes otherwise [6]. We applied the common age definition to the local files. Coverage analyses used round-specific sampling weights, primary sampling units (PSUs), and strata. Survey identifiers were prefixed to the local PSU and stratum codes. S1 Table lists the candidate rounds and screening decisions.

### Outcomes and covariates

We defined receipt of all basic antigens as one bacille Calmette–Guérin dose, three diphtheria, tetanus and pertussis-containing doses (DTP), three non-birth polio doses, and one measles-containing dose by interview [6]. Vaccination recorded on a card or reported by a caregiver counted as receipt. We classified a child as incomplete when at least one required dose was explicitly absent. A history was indeterminate when receipt of one or more doses was unknown and no dose was explicitly absent. An unavailable vaccine field made that round ineligible for the affected composite. For three-dose polio coverage, we required evidence in all three non-birth dose fields. We benchmarked this rule and the basic-antigen outcome against the Tanzania 2022 report [9].

The composite is a harmonized measure of eight doses received by interview. Combination products counted through their relevant antigen fields. The birth polio dose, later measles doses, and additional vaccines in national schedules were outside this composite. We used the standard DHS vaccination recodes and required all three non-birth polio dose fields for three-dose coverage. This approach does not reconstruct each country’s schedule or distinguish oral from inactivated polio vaccine when the recode lacks that detail. A dose recorded after the recommended age could still count if it was received before interview [6].

Secondary outcomes included individual vaccine indicators, zero-dose status defined as no DTP1, and dropout defined as absence of DTP3 among children with DTP1 and classifiable DTP3 status. The core covariates were child age, sex and birth order, maternal age at birth and education, household wealth quintile, and urban or rural residence. Wealth quintiles represent relative position within the national survey. The separate service-contact model included antenatal visits and facility delivery, with analysis restricted to records with both measures observed. The baseline and adjusted core mixed models used the same complete-case sample. We also refitted the core model to the service-contact sample before adding the service variables.

### Statistical analysis

We estimated country-round proportions using DHS sampling weights and Taylor linearization at the PSU level within strata. We used logit-transformed 95% confidence intervals for coverage proportions. Within-survey wealth and residence contrasts were expressed as percentage-point gaps. Pooled baseline and coverage summaries gave equal weight to survey rounds after weighting within each round. Period summaries first averaged the available surveys within each country and period and then gave each represented country equal weight. The common-country comparison used the countries observed in both the earliest and latest periods. These summaries describe the included surveys and do not estimate a population-weighted regional prevalence.

We assigned each round the weighted median interview month on the Gregorian time scale. In five Ethiopian rounds with interview months recorded in the Ethiopian calendar, we used the published Gregorian fieldwork midpoint [10]. Trends were estimated using survey-design-weighted logistic regression with country fixed effects in countries with two or more observed survey dates. We scaled the weights so each included round contributed equally and reported odds ratios per decade. For each repeated country, we also estimated the first-to-last percentage-point difference, combining design-based variances of the two rounds, and divided the difference by the elapsed years.

We estimated covariate associations with logistic mixed models that included country fixed effects, linear interview time, and random intercepts for survey round and PSU. We used the iterative approximation in lme4 (nAGQ = 0), checked optimizer codes and finite standard errors, and calculated approximate variance partition coefficients on the latent scale with individual variance π²/3. Documented PSU-level weights were unavailable for a fully weighted multilevel analysis [11]. We therefore also fitted a separate survey-design-weighted logistic model with country and time effects, using equal total weight per survey round. All covariate models used complete cases.

Sensitivity analyses varied the fieldwork cutoff, pooled weight scaling, inclusion of household wealth, treatment of the unknown response code, and use of card evidence alone. We bounded the mean coverage estimate by assigning all indeterminate histories to nonreceipt and then to receipt. S2–S5 Tables and S2 File provide aggregate results and analysis code.

We summarized the direction and uncertainty of first-to-last changes among countries with repeated rounds. A country was classified as having an increase or decrease supported by its design-based interval when the 95% confidence interval for the percentage-point difference excluded zero. We also compared the observed, unweighted outcome proportions of children retained in and excluded from the core model. We reported optimizer return codes, finite coefficient standard errors and variance components for all mixed models, together with selected design-weighted sensitivity estimates.

### Ethics statement

This study was conducted as an independent research collaboration and was not undertaken on behalf of any author’s affiliated institution. It involved secondary analysis of de-identified Demographic and Health Survey (DHS) microdata, with no participant recruitment, direct contact, or new data collection. The DHS Program authorized Hudson Mumbole to use the approved survey datasets for this registered study in a letter dated 30 November 2026 (AuthLetter_250972). The original surveys’ ethics review and informed-consent procedures are documented in the respective country survey reports. The microdata was used for statistical analysis and reporting in accordance with The DHS Program’s terms of use.

## Results

### Survey selection and baseline characteristics

Of 138 screened rounds, 133 supported estimations of basic vaccination in 37 countries (Fig 1 and fig 2). Four rounds were excluded because the available sampling fields did not support the analytic design: Democratic Republic of the Congo 2007, Malawi 2004, Senegal 2005, and Uganda 2011. Senegal 1997 supported baseline assessment but lacked populated standard vaccine fields. Of 234,315 eligible children in coverage rounds, 233,296 had classifiable histories and 1,019 had indeterminate histories.

**Fig 1.**
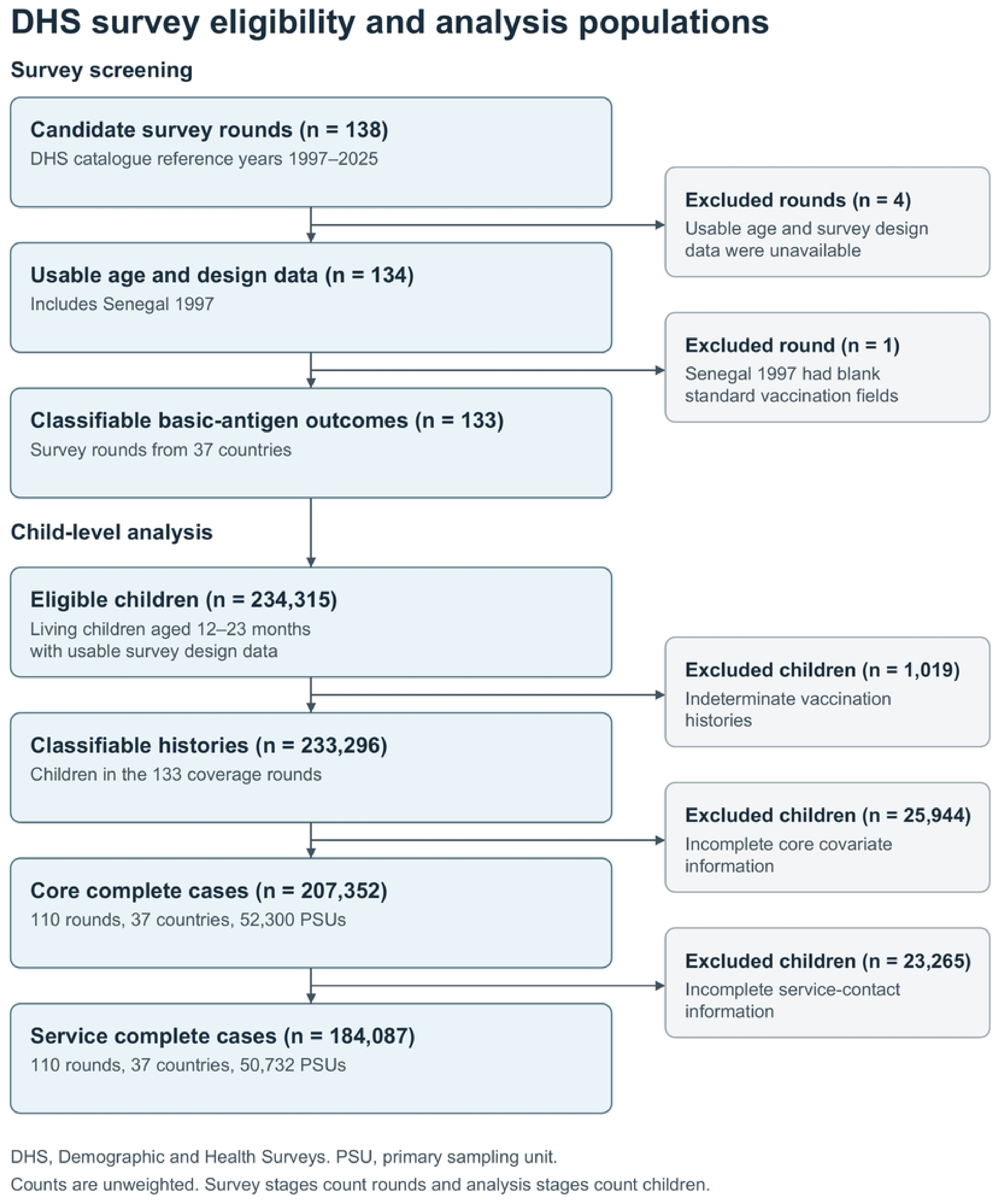
Survey eligibility and analysis populations

**Fig 2.**
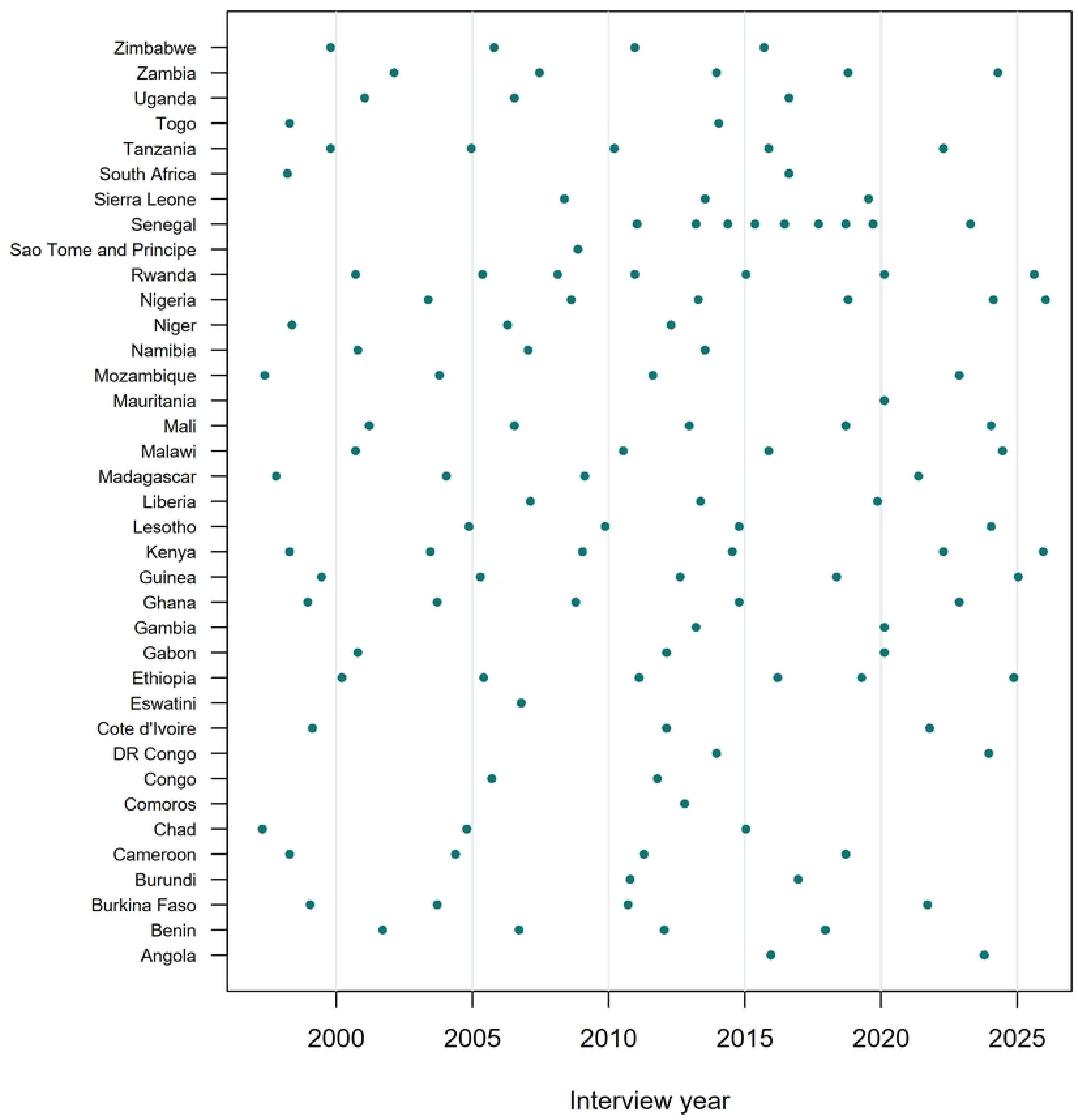
Included surveys by country and interview year

Fig 2. Survey rounds contributing basic vaccination estimates. Each dot represents a country-round. The horizontal axis shows the weighted median interview date or Gregorian fieldwork midpoint.

Counts are unweighted. The service and core models use complete records for their respective covariates.

The core and service-contact models included 207,352 and 184,087 children, respectively. Table 1 describes the children in the coverage rounds. National survey weights were used within each round before aggregation.

**Table 1.** Baseline characteristics in survey rounds with basic vaccination coverage.

| **Characteristic** | **Unweighted n** | **Equal-round summary** | **Measure** |
|---|---|---|---|
| Child age at interview, months | 234,315 | 17.2 | Mean |
| Maternal age at birth, years | 234,315 | 27.1 | Mean |
| Sex · Female | 116,018 | 49.5% | % of all eligible |
| Sex · Male | 118,297 | 50.5% | % of all eligible |
| Birth order · First | 51,769 | 23.2% | % of all eligible |
| Birth order · Fourth or later | 100,691 | 41.0% | % of all eligible |
| Birth order · Second | 44,726 | 19.7% | % of all eligible |
| Birth order · Third | 37,129 | 16.0% | % of all eligible |
| Maternal education · Missing | 11 | 0.0% | % of all eligible |
| Maternal education · None | 95,658 | 38.4% | % of all eligible |
| Maternal education · Primary | 78,551 | 34.7% | % of all eligible |
| Maternal education · Secondary or higher | 60,095 | 26.9% | % of all eligible |
| Wealth quintile · Middle | 41,451 | 16.6% | % of all eligible |
| Wealth quintile · Missing | 26,140 | 17.3% | % of all eligible |
| Wealth quintile · Poorer | 45,195 | 17.7% | % of all eligible |
| Wealth quintile · Poorest | 52,639 | 18.7% | % of all eligible |
| Wealth quintile · Richer | 36,824 | 15.8% | % of all eligible |
| Wealth quintile · Richest | 32,066 | 13.8% | % of all eligible |
| Residence · Rural | 164,136 | 69.2% | % of all eligible |
| Residence · Urban | 70,179 | 30.8% | % of all eligible |
| Antenatal visits · 1-3 | 71,388 | 29.7% | % of all eligible |
| Antenatal visits · 4 or more | 117,922 | 52.3% | % of all eligible |
| Antenatal visits · Missing | 14,606 | 6.4% | % of all eligible |
| Antenatal visits · None | 30,399 | 11.7% | % of all eligible |
| Place of delivery · Facility | 127,333 | 55.8% | % of all eligible |
| Place of delivery · Missing | 21,297 | 8.1% | % of all eligible |
| Place of delivery · non-facility | 85,685 | 36.1% | % of all eligible |

DHS weights were applied within round. Summary means and percentages give each round equal weight. Continuous variables use observed values, and categorical denominators include missing values.

### Vaccine coverage and trends

Median all-basic-antigen coverage across survey rounds was 55.2% (IQR 38.2–69.1), ranging from 5.9% in Gabon (2012) to 95.5% in Rwanda (2019-20). Mean round DTP1 coverage was 82.2% and mean DTP3 coverage was 68.9%. Mean round zero-dose prevalence was 17.8%, and average dropout among DTP1 recipients was 18.6%. Each survey round contributed equally to these averages after applying DHS weights within rounds. The Tanzania 2022 coding check reproduced the published estimates of 52.6% for all basic antigens and 58.9% for three polio doses after rounding [9].

The latest available estimates differed substantially by country, with varying survey reference years (Fig 3). Coverage for individual outcomes and the two unknown-history bounds is summarized in Table 2. S2 Table reports each country-round estimate.

**Fig 3.**
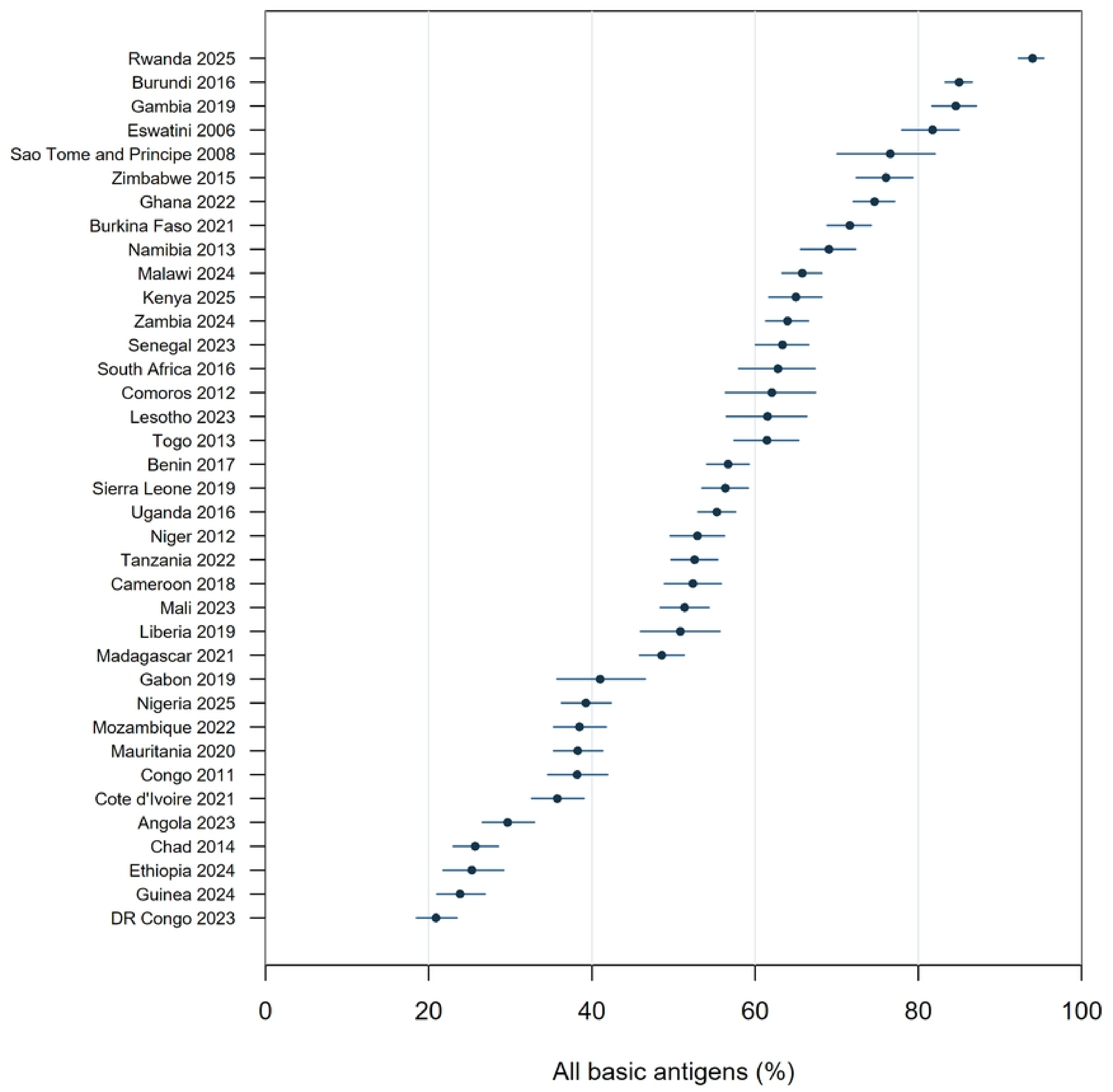
Latest available survey coverage by country

**Table 2.** Vaccination coverage and series completion.

| **Endpoint** | **Rounds** | **Classifiable n** | **Meeting endpoint n** | **Mean round estimate (%)** |
|---|---|---|---|---|
| All basic antigens | 133 | 233,296 | 120,054 | 53.2 |
| BCG | 133 | 233,744 | 195,522 | 85.6 |
| DTP1 | 133 | 232,955 | 188,035 | 82.2 |
| DTP2 | 133 | 232,820 | 175,592 | 76.8 |
| DTP3 | 133 | 232,820 | 157,754 | 68.9 |
| Polio dose 1 recorded | 133 | 233,665 | 199,693 | 86.7 |
| Polio dose 2 recorded | 133 | 233,382 | 184,321 | 80.1 |
| Three non-birth polio doses | 133 | 233,382 | 151,396 | 66.4 |
| First measles-containing vaccine dose | 133 | 232,305 | 162,872 | 71.4 |
| Zero dose (no DTP1) | 133 | 232,955 | 44,920 | 17.8 |
| DTP dropout among DTP1 recipients | 133 | 187,900 | 30,822 | 18.6 |
| All basic antigens, card documented | 133 | 234,134 | 100,240 | 44.9 |
| All basic antigens, code 8 as no | 133 | 234,050 | 120,054 | 53.0 |
| Lower bound for indeterminate histories | 133 | 234,315 | 120,054 | 52.9 |
| Upper bound for indeterminate histories | 133 | 234,315 | 121,073 | 53.4 |

Fig 3. Basic vaccination coverage in the latest survey for each country. Points are survey estimates and bars are design-based 95% confidence intervals. Labels show DHS reference years.

Mean coverage gives each survey round equal weight after weighting within rounds. Dropout concerns DTP1 recipients with observed DTP3 status.

Across the 15 countries observed in both 1997–2005 and 2020–2025, the mean difference was +4.9 percentage points. The survey-design-weighted within-country odds ratio per decade was 1.24 (1.22–1.27). Under the strict fieldwork window, it was 1.24 (1.22–1.27). The strict window retained 130 coverage rounds before limiting trend estimation to countries with repeated surveys. Kenya and Nigeria had 2025 DHS reference years and continued fieldwork into 2026.

Equal-country mean coverage was 46.0% in 1997–2005, 55.6% in 2006–2014, 58.1% in 2015– 2019, and 50.8% in 2020–2025. These estimates include different sets of countries. The pooled trend models and period summaries are shown in Table 3. S3 Table and S1–S4 Figs show country-specific changes.

**Table 3.** Period summaries and pooled within-country trend estimates.

| **Period or trend model** | **Countries** | **Children** | **Coverage or odds ratio (95% CI)** |
|---|---|---|---|
| 1997-2005 | 26 | — | 46.0% |
| 2006-2014 | 34 | — | 55.6% |
| 2015-2019 | 20 | — | 58.1% |
| 2020-2025 | 19 | — | 50.8% |
| Within-country trend | — | 229,654 | 1.24 (1.22–1.27) |
| Within-country trend, strict fieldwork | — | 223,544 | 1.24 (1.22–1.27) |

Among the 33 countries with repeated observations, 21 had higher and 12 had lower point estimates in their last observed round. The 95% confidence intervals excluded zero in the direction of an increase for 18 countries and a decrease for 8. First-to-last changes ranged from -24.7 to +41.7 percentage points. These comparisons span different years, and the intervals are interpreted descriptively without adjustment for multiple comparisons.

Period values are coverage percentages. Model values are odds ratios per decade with 95% confidence intervals. Countries contribute equally to period summaries. The pooled models use country fixed effects, design-based uncertainty, and equal total weight per round.

### Socioeconomic gaps and associated factors

In the latest available national surveys, the median richest-minus-poorest gap was +11.9 percentage points across 37 countries with both wealth groups observed. The median urban-minus-rural gap was +4.6 percentage points across 37 countries. The latest reference years varied by country.

Fig 4 shows period averages for wealth and residence gaps. S5 and S6 Figs show the latest estimates by country.

**Fig 4.**
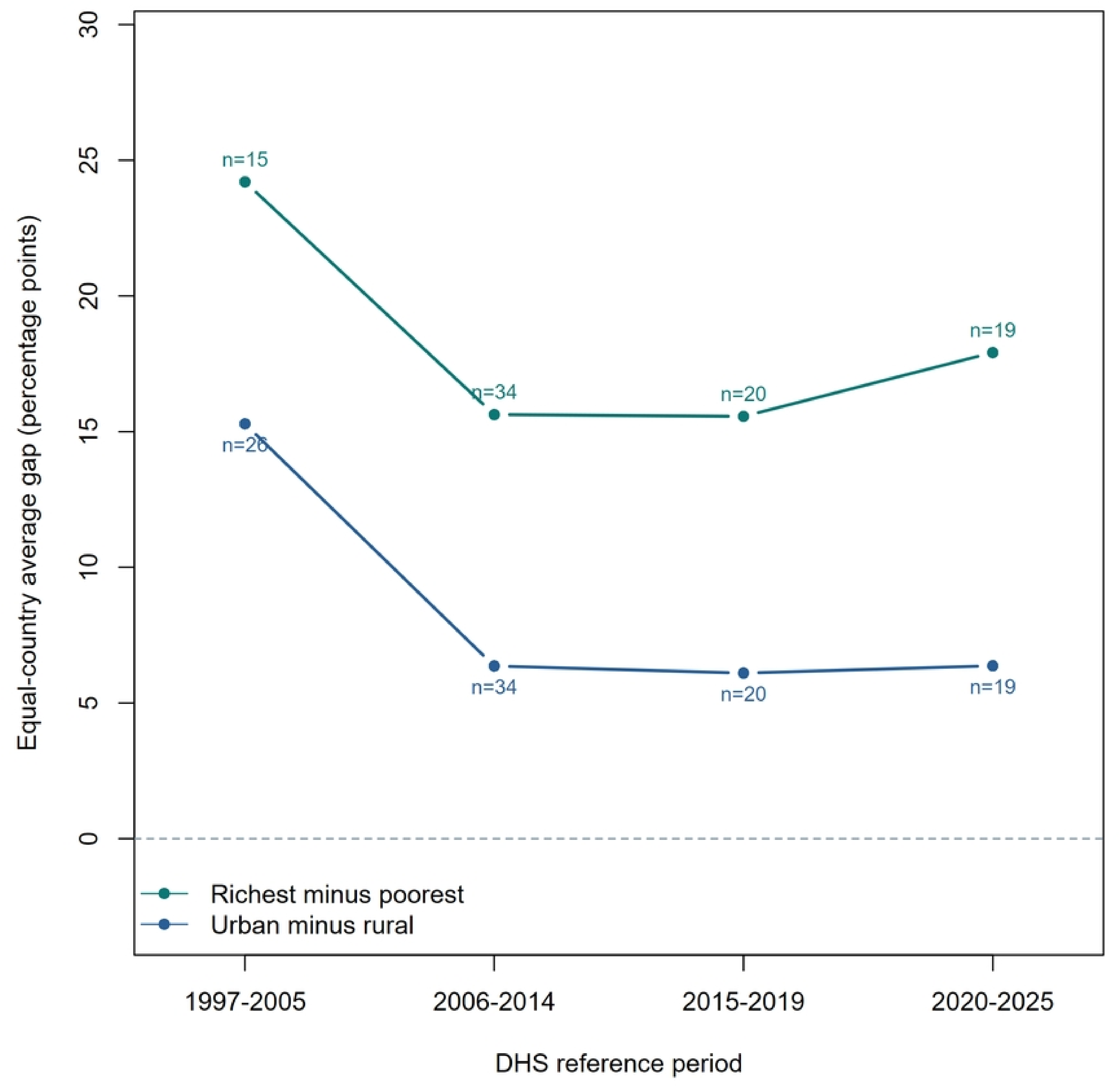
Wealth and residence gaps by period

Fig 4. Wealth and residence gaps across survey periods. Each point gives the mean across countries with an estimate in the period, with equal country weights. Labels indicate the number of contributing countries.

The mixed core model gave an adjusted odds ratio of 2.03 (95% CI 1.93–2.13) for the richest versus poorest quintile. The corresponding survey-design-weighted estimate was 1.80 (1.69– 1.92). Odds ratios were 1.91 (1.85–1.98) for secondary or higher maternal education versus no education and 1.03 (0.99–1.06) for rural versus urban residence. In the restricted service-contact sample, the adjusted odds ratios were 3.52 (3.36–3.69) for at least four antenatal visits versus none and 1.46 (1.42–1.51) for facility versus non-facility delivery. On those same records, the richest-to-poorest estimate was 2.06 (1.96–2.16) before and 1.61 (1.53–1.70) after adding service-contact variables.

The core model indicated that 8.0% of latent variance was shared by children in the same round but different PSUs and 26.7% by children in the same PSU. Table 4 shows covariate estimates. S4 Table provides model diagnostics and sensitivity analyses.

**Table 4.** Factors associated with receiving all basic antigens.

| **Characteristic** | **Mixed core aOR (95% CI)** | **Design-weighted core aOR (95% CI)** | **Mixed service aOR (95% CI)** |
|---|---|---|---|
| Interview year, per decade | 1.24 (1.03–1.51) | 1.19 (1.16–1.22) | 1.11 (0.92–1.34) |
| Child age, per month | 1.02 (1.02–1.02) | 1.02 (1.01–1.02) | 1.02 (1.02–1.02) |
| Female vs male | 1.00 (0.98–1.02) | 1.00 (0.97–1.02) | 1.01 (0.99–1.03) |
| Second birth vs first | 0.90 (0.87–0.93) | 0.90 (0.87–0.95) | 0.94 (0.90–0.97) |
| Third birth vs first | 0.86 (0.83–0.90) | 0.87 (0.83–0.92) | 0.91 (0.88–0.95) |
| Fourth or later birth vs first | 0.75 (0.72–0.78) | 0.75 (0.72–0.79) | 0.82 (0.78–0.85) |
| Maternal age at birth, per five years | 1.11 (1.10–1.12) | 1.11 (1.10–1.13) | 1.10 (1.08–1.11) |
| Primary education vs none | 1.46 (1.42–1.51) | 1.44 (1.39–1.50) | 1.32 (1.28–1.37) |
| Secondary or higher education vs none | 1.91 (1.85–1.98) | 1.81 (1.73–1.90) | 1.61 (1.55–1.67) |
| Poorer vs poorest | 1.24 (1.20–1.28) | 1.23 (1.18–1.28) | 1.16 (1.12–1.20) |
| Middle vs poorest | 1.41 (1.36–1.46) | 1.38 (1.32–1.44) | 1.25 (1.21–1.30) |
| Richer vs poorest | 1.63 (1.57–1.69) | 1.54 (1.47–1.62) | 1.36 (1.31–1.42) |
| Richest vs poorest | 2.03 (1.93–2.13) | 1.80 (1.69–1.92) | 1.61 (1.53–1.70) |
| Rural vs urban | 1.03 (0.99–1.06) | 1.09 (1.04–1.14) | 1.10 (1.06–1.14) |
| 1–3 antenatal visits vs none | — | — | 2.80 (2.67–2.94) |
| 4 or more antenatal visits vs none | — | — | 3.52 (3.36–3.69) |
| Facility vs non-facility delivery | — | — | 1.46 (1.42–1.51) |

aOR, adjusted odds ratio. CI, confidence interval. The mixed models are unweighted. The design-weighted comparator uses country fixed effects. Service models use the restricted complete-case sample.

Treating unknown code 8 as nonreceipt gave a mean round basic-antigen coverage estimate of 53.0%. Mean lower and upper bounds across indeterminate histories were 52.9% and 53.4%. The card-documented mean was 44.9%, reflecting both receipt and available documentation.

Of the 233,296 children with classifiable outcomes, 25,944 (11.1%) were excluded from the core model because of incomplete covariate information. The unweighted proportion who received all basic doses was 52.2% among those retained and 45.3% among those excluded. All four mixed models returned optimizer code 0 and finite coefficient standard errors. Both estimated random-intercept variances were positive in every model. Table 5 reports these checks and the main wealth sensitivity estimates. The richest-to-poorest association remained positive under the strict fieldwork window, alternative weight scaling and alternate vaccination coding.

**Table 5.** Mixed-model diagnostics and sensitivity of the richest-to-poorest association.

| **Model or sensitivity** | **Children** | **Optimizer code** | **Finite SEs** | **Round / PSU variance or aOR (95% CI)** |
|---|---|---|---|---|
| Baseline | 207,352 | 0 | Yes | 0.363 / 1.027 |
| Core | 207,352 | 0 | Yes | 0.360 / 0.838 |
| Core on service sample | 184,087 | 0 | Yes | 0.355 / 0.796 |
| Service | 184,087 | 0 | Yes | 0.350 / 0.669 |
| Design-weighted core | 207,352 | — | — | 1.80 (1.69–1.92) |
| Design-weighted original weights | 207,352 | — | — | 1.85 (1.75–1.96) |
| Design-weighted strict fieldwork | 202,417 | — | — | 1.79 (1.68–1.91) |
| Design-weighted unknown code 8 as no | 207,954 | — | — | 1.80 (1.69–1.92) |
| Design-weighted card documented | 208,007 | — | — | 1.62 (1.52–1.73) |

PSU, primary sampling unit. SE, standard error. aOR, adjusted odds ratio. Optimizer and variance columns apply to the approximate mixed models. The finite-SE check is not a formal positive-definite Hessian test. The design-weighted rows give adjusted odds ratios for the richest versus poorest wealth quintile.

## Discussion

Across nearly three decades of observations, median coverage of all basic antigens was 55.2%. The pooled trend was positive, and the 15 countries represented in both the first and last periods improved by an average of 4.9 percentage points. The country trajectories and changing set of contributing countries explain why the positive pooled slope should be interpreted alongside the period-specific and country-specific estimates. The historical DHS analyses [3, 4, 5] similarly emphasize persistent variation across settings, even when coverage improves overall.

The difference between DTP1 and DTP3 coverage indicates that a portion of children who start a vaccine series do not complete it. Zero-dose prevalence captures a distinct problem with initial access. Comparing both indicators can help immunization programs decide whether to focus on reaching children who have had no DTP-containing dose or following up with children who have started the series [2, 3, 4, 5].

Urban coverage was typically higher in the latest-survey comparisons, yet the survey-design-weighted core model associated rural residence with slightly higher odds after adjustment (1.09 (1.04–1.14)). In the broader model that omitted wealth, rural residence was associated with lower odds (0.82 (0.79–0.85)). Differences in both covariates and the analytic sample can contribute to this reversal. The residence estimates therefore depend on the comparison being made.

The positive wealth association persisted under separate survey-design weighting. The service-contact associations may indicate opportunities to link maternal and child health services. They can also reflect shared access to care, differences in health-seeking behavior, and unmeasured factors. The concentration of residual variation within PSUs supports examining local barriers, while the variance components do not identify specific mechanisms.

### Strengths and limitations

Coverage estimates made use of the national survey designs, a common age range, and explicit denominators. Comparing the same countries across periods reduced the influence of changing survey participation. The local files could still differ in questionnaire universes, recording practices, and coverage of polio formulations. The Tanzania benchmark checked one survey. Survey-level validation across the remaining releases was incomplete. Card availability and caregiver recall can vary across settings and wealth groups. We excluded four rounds with unresolved sampling information and could not derive a composite estimate for Senegal 1997. Fieldwork dates and years represented varied by country.

Caregiver reports can omit doses or misstate their number or sequence. Card availability can vary with household resources, residence and how recently a child used services. The lower card-only estimate therefore reflects both vaccine receipt and documentation. The narrow unknown-history bounds apply to records with indeterminate outcomes in the included rounds. They do not quantify misclassification of reported doses, information gaps in excluded rounds, or selection into the complete-case models. No missing covariates were imputed.

The complete-case analyses used fewer rounds than the coverage analysis. Wealth quintiles describe relative rank within surveys, and the service-contact models use restricted records. The mixed-model approximation and lack of matched PSU-level weights limit the interpretation of model-based estimates. The design-weighted sensitivity model provides a complementary estimate on the core sample. The observational, cross-sectional design supports interpretation as associations rather than causal effects.

Country fixed effects account for stable differences across countries. A common linear time term summarizes change across the observed rounds, and the pooled models did not estimate a separate temporal slope for every country. Changes in vaccine supply, outreach, conflict, service access or health-seeking behavior within countries could confound the estimated associations. Adding antenatal care and delivery setting may also adjust for pathways linking household resources to vaccination. The same-sample comparison shows how the coefficient changes with this adjustment and cannot distinguish confounding from mediation.

## Conclusions

In the included surveys, changes in coverage over time coexisted with large differences between countries and across wealth groups. Monitoring initiation, completion and equity separately can help programs distinguish different gaps in vaccine delivery.

## Data availability

The individual-level records are available from The DHS Program through its registration and access procedure [12]. Other eligible researchers can request the surveys identified by survey ID in S1 Table through https://dhsprogram.com/data/available-datasets.cfm. The DHS microdata is subject to the provider’s conditions of use. Aggregate estimates and analysis scripts are supplied as supporting files.

## Data Availability

Data is available upon request

https://dhsprogram.com/data/available-datasets.cfm

## Acknowledgments

We acknowledge the survey participants, national survey teams, and The DHS Program for collecting and making the data available for secondary analysis.

## Supporting information

*Supplementary tables and figures*

S1 Table. Survey-round eligibility and sample audit.

S2 Table. Survey-round coverage estimates, baseline measures, and denominators.

S3 Table. First-to-last basic vaccination coverage changes by country.

S4 Table. Model estimates, variance components, diagnostics, and sensitivity analyses.

S5 Table. Wealth and residence coverage contrasts by survey round.

S1 Fig. Within-country coverage trends in the first group of countries.

S2 Fig. Within-country coverage trends in the second group of countries.

S3 Fig. Within-country coverage trends in the third group of countries.

S4 Fig. Within-country coverage trends in the fourth group of countries.

S5 Fig. Wealth gaps in the latest observed survey in each country.

S6 Fig. Urban–rural gaps in the latest observed survey in each country.

S1 File. Cross-sectional reporting checklist keyed to manuscript sections.

S2 File. Analysis scripts, survey inventory and reproducibility instructions.

## References

1. Shattock AJ, Johnson HC, Sim SY, Carter A, Lambach P, Hutubessy RCW, et al. Contribution of vaccination to improved survival and health: modelling 50 years of the Expanded Program on Immunization. Lancet. 2024;403(10441):2307–2316. 10.1016/S0140-6736(24)00850-X

2. UNICEF, World Health Organization. Global childhood immunization coverage inches forward despite conflict and hesitancy. 15 July 2026. https://www.who.int/news/item/15-07-2026-global-childhood-immunization-coverage-inches-forward-despite-conflict-and-hesitancy---unicef--who

3. Bobo FT, Asante A, Woldie M, Dawson A, Hayen A. Child vaccination in sub-Saharan Africa: increasing coverage addresses inequalities. Vaccine. 2022;40(1):141–150. 10.1016/j.vaccine.2021.11.005

4. Jean Simon D, Kondo Tokpovi VC, Dianou K, Okonji OC, Kiragu A, Olorunsaiye CZ, et al. Regional, subregional and country-level full vaccination coverage in children aged 12–23 months for 34 countries in sub-Saharan Africa: a global analysis using Demographic and Health Survey data. BMJ Glob Health. 2025;10(3):e018333. 10.1136/bmjgh-2024-018333

5. Nguyen PT, Nakamura R, Shimadzu H, Abubakar AK, Le PM, Nguyen HV, et al. Progress and inequality in child immunization in 38 African countries, 2000–2030: a spatio-temporal Bayesian analysis at national and sub-national levels. PLoS Med. 2025;22(7):e1004664. 10.1371/journal.pmed.1004664

6. The DHS Program. Guide to DHS Statistics. DHS-8. ICF; December 2023. https://dhsprogram.com/pubs/pdf/DHSG1/Guide_to_DHS_Statistics_DHS-8.pdf

7. United Nations Statistics Division. Standard country or area codes for statistical use (M49). https://unstats.un.org/unsd/methodology/m49/

8. The DHS Program. DHS Program API: survey and dataset metadata. Accessed 2 December 2026. https://api.dhsprogram.com/

9. The DHS Program. Tanzania Demographic and Health Survey and Malaria Indicator Survey 2022 Final Report. Table 10.3. https://dhsprogram.com/pubs/pdf/FR382/FR382.pdf

10. The DHS Program. The DHS Contraceptive Calendar Tutorial. Section 1.4.3, Survey-specific modifications. https://www.dhsprogram.com/data/calendar-tutorial/upload/DHS-Contraceptive-Calendar-Tutorial.pdf

11. Elkasabi M, Ren R, Pullum TW. Multilevel Modeling Using DHS Surveys: A Framework to Approximate Level-Weights. DHS Methodological Reports No. 27. ICF; 2020. https://dhsprogram.com/pubs/pdf/MR27/MR27.pdf

12. The DHS Program. Available datasets and data access. https://dhsprogram.com/data/available-datasets.cfm

